# Uneven progress in survival across high-income Asia: a comparative analysis of age, cause, and geographic inequalities

**DOI:** 10.64898/2026.12.21.26371090

**Authors:** Jing-Zhong Wang, Shuhei Nomura, Angela Y Chang, Hsien-Ho Lin

## Abstract

**Background:** Taiwan has near-universal health insurance, yet its life expectancy has risen more slowly than in neighbouring high-income Asian countries. We aimed to identify the age groups and causes of death underlying this slower progress and to compare geographic inequalities with neighbouring countries.

**Methods:** We analysed cause-specific mortality for 2000–2019 from World Health Organization Global Health Estimates for Japan, the Republic of Korea, and Singapore, and from the national death registry for Taiwan, harmonised to a common classification. Arriaga decomposition quantified age- and cause-specific contributions to life expectancy change by sex. Subnational life expectancy in 2019 was compared across 20 Taiwanese counties, 47 Japanese prefectures and 17 Korean provinces.

**Results:** Taiwan gained less life expectancy (males: 3.6 years; females: 4.3 years) than Korea (8.1; 6.9) and Singapore (5.7; 5.6). Reductions in cardiovascular and cancer mortality were the leading contributors in most country-sex groups but contributed less in Taiwan, where unintentional injuries were the largest single contributor among males. Gains were particularly limited among Taiwanese men aged 40–59 years. Among males, the subnational range of life expectancy in Taiwan was 9.4 years (95% confidence interval: 8.4, 10.3) versus 4.0 years in Japan and 3.1 years in Korea; among females, Taiwan’s interquartile range was about twice that in both countries.

**Conclusions:** Near-universal financial coverage has not by itself translated into sustained and equitable survival gains in Taiwan. Stronger prevention and long-term management of chronic disease, suicide prevention, and attention to disadvantaged areas are needed, particularly for midlife men.

## Introduction

Although many high-income countries have removed broad financial barriers to health care, rapid population ageing, complex chronic conditions, and persistent health inequalities remain major challenges to sustaining improvements in population survival. While achieving universal health coverage (UHC) provides an essential foundation, high-income countries increasingly face divergent life expectancy trajectories^1^. This divergence suggests that achieving financial coverage alone is insufficient, and gaps in disease prevention, risk-factor control, and equitable care delivery can critically constrain further health gains.

Japan, the Republic of Korea (hereafter “Korea”), Singapore, and Taiwan share broadly similar demographic transitions, income levels, and the early achievement of near-universal financial coverage for health care, albeit through different financing models (see **Supplementary Table S1** for the comparison)^2–5^. Japan has the world’s highest life expectancy and experienced population ageing earliest, whereas Korea, Singapore, and Taiwan underwent rapid economic development since the 1960s followed by highly compressed population ageing. Taiwan’s National Health Insurance (NHI) has covered over 99% of the population since 2013^2^, yet its life expectancy has improved more slowly than in Korea and Singapore. In 2019, the life expectancy at birth in Taiwan was 80.9 years, lagging behind Japan (84.5 years), Korea (83.7 years), and Singapore (83.9 years)^6,7^. Since 2004, Taiwan has had the highest age-standardised mortality rate of the four, with particularly wide gaps among adults younger than 70 years^8^, a concern amid rapid ageing, low fertility, and slower economic growth^9^.

Previous comparisons have documented Taiwan’s slower progress at the national level, but have not jointly examined the age groups and causes responsible or whether the disadvantage is nationwide or geographically concentrated. In this study, we conducted a comparative decomposition analysis across Taiwan and selected high-income Asian countries to quantify the contributions of age- and cause-specific mortality to changes in life expectancy between 2000 and 2019 by sex. To place these national findings in geographic context, we additionally compared subnational distributions of life expectancy across Taiwan, Japan, and Korea to assess whether geographic inequalities in life expectancy were wider in Taiwan than in Japan and Korea.

## Methods

### National mortality data

Cause-specific mortality data for Japan, Korea, and Singapore during 2000–2019 were obtained from the World Health Organization (WHO) Global Health Estimates (GHE) 2021 database^10^. We restricted our analysis to the period 2000–2019 to avoid potential mortality distortions associated with the COVID-19 pandemic.

To maximise the accuracy of country-specific mortality estimates, Taiwan’s cause-of-death data were obtained directly from the national Cause-of-Death Statistics maintained by the Ministry of Health and Welfare, which covers the entire population with >99% completeness^11^. The data were harmonised to the WHO Global Health Estimates cause classification framework to ensure comparability across countries, with garbage codes redistributed using a naïve Bayes classifier (**Supplementary Text S1**, **Tables S2** and **S3**).

### Life table estimation

Life expectancy was estimated using standard abridged life tables. Values of the average number of person-years lived below age 5 were taken from the Coale–Demeny relations reported by Preston et al.^12^. For ages 70 and above, average number of person-years lived was derived by the Kannisto–Thatcher method, fitting a logistic model to the probability of dying across ages 70–84 and extrapolating single-year mortality to age 129^13,14^. Person-years above 85 were obtained from this extrapolated single-year life table rather than from the observed death rate in the open interval, because the crude mortality rate at ages 85 years and older may be biased downward when the oldest-old population is growing rapidly.

### Life expectancy decomposition

To assess the contributions of age groups and causes of death to within-country changes in life expectancy between 2000 and 2019, we applied the Arriaga decomposition method (**Supplementary Text S2**)^15^. For the open-ended age group, cause-specific contributions were allocated using the life-table mortality rate (survivors at age 85 divided by person-years lived above 85), consistent with the extrapolated closure of the life table. To assess whether our findings depended on the data source for Taiwan, we repeated the decomposition using WHO GHE estimates for Taiwan in place of the national death registry (**Supplementary Text S1**).

### Subnational mortality data and life expectancy estimation

Subnational analyses used 2019 deaths and population for first-level administrative divisions: 47 prefectures in Japan, with deaths from the Excess and Exiguous Deaths in Japan open data dashboard, which compiles Vital Statistics from the Ministry of Health, Labour and Welfare^16^, and population from the Statistics Bureau of Japan^17^; 17 provinces in Korea, from the Korean Statistical Information Service^18^; and 20 counties in Taiwan, from registered deaths and population by township aggregated to counties^19^. Kinmen and Lienchiang were excluded because their registered and resident populations differ substantially, and Singapore was excluded as a city-state. Subnational life tables used a single 0–4 year age group because finer age data were unavailable, which is unlikely to introduce substantive bias given very low child mortality. Distributions were displayed as complementary cumulative distribution functions, showing the proportion of regions with life expectancy above a given threshold.

Uncertainty was quantified by Monte Carlo simulations^20^. Age-specific death counts were redrawn 1000 times from Poisson distributions with means equal to the observed counts, and life tables were recomputed. The 95% confidence intervals (CIs) were taken as the 2.5^th^ and 97.5^th^ percentiles of the simulated values, with all comparisons computed within each simulation.

### Statistical analysis and software

All data processing and analyses were performed using R statistical software (version 4.6.0). This study is reported in accordance with the Guidelines for Accurate and Transparent Health Estimates Reporting (GATHER) statement.

## Results

### National life expectancy and trends

Between 2000 and 2019, life expectancy improved across all countries, though magnitudes varied (**Supplementary Figure S1**). Korea showed the largest increase (males: 8.1 years; females: 6.9 years), while Japan had the highest longevity throughout the period. Taiwan exhibited slower progress (males: 3.6 years; females: 4.3 years), being overtaken by Korea and falling further behind Singapore.

### Cause-specific contributions to life expectancy gains

Decomposition by cause of death revealed that mortality reductions in cardiovascular diseases made the largest contribution to life expectancy gains in every country-sex group except Taiwanese males, for whom unintentional injuries made the single largest contribution (0.97 years, compared with 0.85 years for cardiovascular diseases; **Figure 1**, **Supplementary Table S4**). Malignant neoplasms ranked second in Korea and Singapore for both sexes and among Japanese males, whereas respiratory infections ranked second among Japanese females and diabetes mellitus among Taiwanese females. Cardiovascular contributions were particularly large in Korea and Singapore, where gains exceeded two years for both sexes. Japan and Taiwan showed smaller yet steady improvements, each contributing 0.85–1.77 years. Improvements from malignant neoplasm mortality reduction were comparatively stable, though smaller in Taiwan and Japan (0.5–1.2 years) than in Korea and Singapore (1.0–2.0 years).

**Figure 1.**
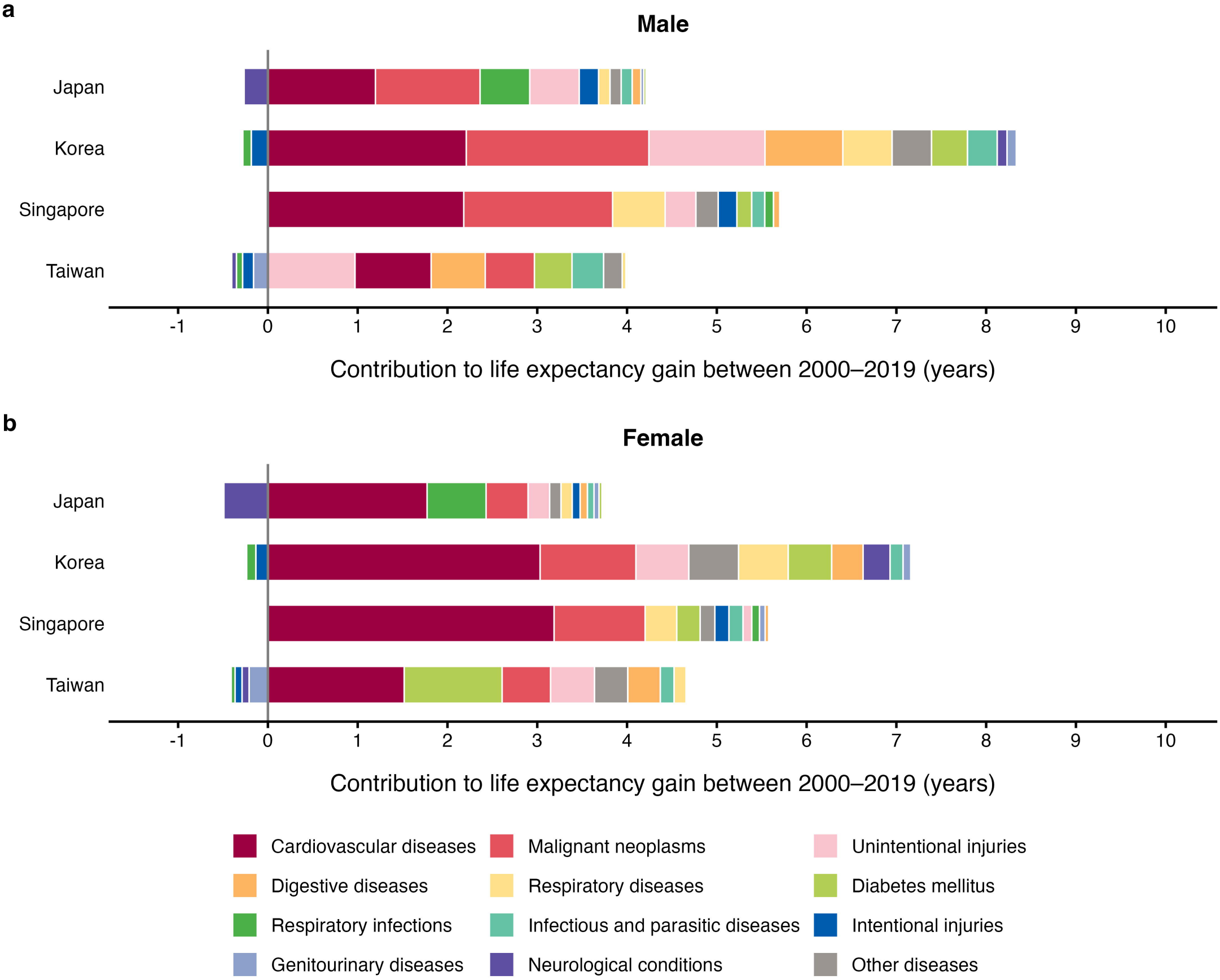
Cause-specific contributions to life expectancy change between 2000 and 2019, stratified by sex. Cause-specific contribution to life expectancy changes between 2000 and 2019 for (a) males and (b) females. Positive values indicate years of life expectancy gained due to mortality reductions in the specified cause; negative values indicate years lost due to mortality increases. Certain cause-of-death categories were aggregated for visual clarity; level-2 categories contributing less than 0.20 years in absolute terms in every country-sex group were combined into “Other diseases” (see **Supplementary Table S3** for detailed classifications). Alt text: A two-panel stacked bar chart illustrating cause-specific contribution to life expectancy changes between 2000 and 2019 for males (a) and females (b) across Japan, Korea, Singapore, and Taiwan. The horizontal axis measures the contribution in years, ranging from negative values (life expectancy losses) to positive values (life expectancy gains). Each horizontal bar is divided into colour-coded segments representing different causes of death, such as cardiovascular diseases, malignant neoplasms, and unintentional injuries. Cardiovascular diseases and malignant neoplasms represent the largest positive contributing segments for most country-sex groups. A notable exception is Taiwanese males, where unintentional injuries form the single largest positive segment. Negative contributions extending to the left of the zero axis include neurological conditions for both sexes in Japan, and intentional injuries for both sexes in Korea and Taiwan. Overall, Korea displays the longest stacked bars extending to the right, indicating the largest total life expectancy gains across causes for both sexes.

Cardiovascular contributions were larger in females in all four countries, although total gains were larger in males in Japan and Korea, similar between sexes in Singapore, and larger in females in Taiwan. Males gained more from injury-related causes and females from diabetes mellitus in most countries. Korea improved across almost all causes, Singapore also gained from respiratory diseases and Japan from respiratory infections, whereas a substantial share of Taiwan’s gains came from unintentional injuries (especially among males), digestive diseases, and diabetes mellitus.

By cancer sites, stomach, liver and lung cancer were the main contributors overall (**Supplementary Figure S2**, **Table S5**). Korea and Japan benefited substantially from stomach and liver cancer and Singapore from the lung and colorectal cancers, whereas Taiwan’s gains came predominantly from liver cancer among males and cervical cancer among females.

### Age-specific patterns

In all countries, life expectancy gains increased progressively with age (**Figure 2**, **Supplementary Table S6**). Japan, Korea, and Singapore achieved broad-based improvements across adult and older age groups, whereas in Taiwan men in their 40s and 50s showed limited progress despite notable gains at older ages. Expressed as a proportion of total life expectancy gains, Taiwan’s contributions were relatively greater among young adults but smaller among middle-aged men than in the comparator countries (**Supplementary Figure S3**).

**Figure 2.**
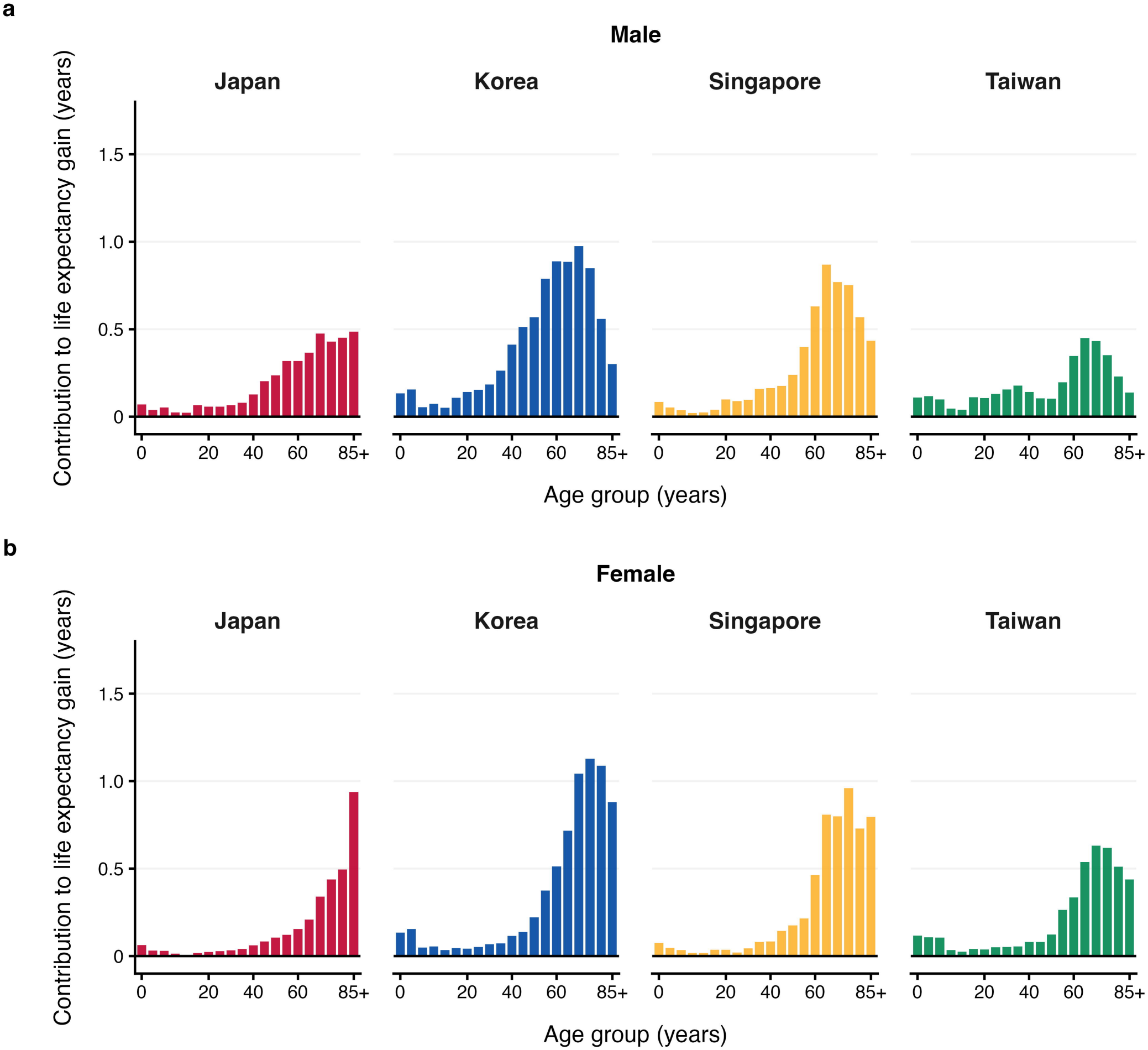
Age-specific contribution to life expectancy changes between 2000 and 2019, stratified by sex. Age-specific contribution of the gain in life expectancy between 2000 and 2019. Each bar represents the number of years contributed by the specific age group to the overall net increase in life expectancy. Age groups are defined as neonates (0–27 days), infants (1–11 months), early childhood (1–4 years), and subsequent five-year intervals up to 85+ years. Alt text: A two-panel faceted bar chart illustrating age-specific contributions to life expectancy changes between 2000 and 2019 for males (a) and females (b) across Japan, Korea, Singapore, and Taiwan. The horizontal axis indicates age groups from 0 to 85+ years, and the vertical axis displays the contribution to life expectancy gain in years, ranging from 0 to 1.5. Across most countries and both sexes, life expectancy gains increase progressively with age, peaking in older adulthood (60–80 years). Korea displays the highest peak contributions for both sexes. In contrast, Taiwan exhibits overall smaller gains, with a noticeably depressed contribution among men in the middle-age groups (40–59 years) compared to the other three countries. Japan shows a distinct, prominent contribution from the 85+ age group, particularly among females.

We further decomposed the age- and cause-specific contributions among men aged 40–59 (**Figure 3**). Korea showed the largest gains, driven by reductions in malignant neoplasms and cardiovascular diseases, while Japan and Singapore achieved moderate but consistent improvements across chronic diseases. By comparison, Taiwan displayed smaller gains from cardiovascular diseases and neoplasms, yet relatively larger gains from diabetes mellitus and digestive diseases. The more limited reductions in major chronic diseases, together with modest negative contributions from several causes, most notably intentional injuries, resulted in slower overall progress among Taiwanese men in midlife.

**Figure 3.**
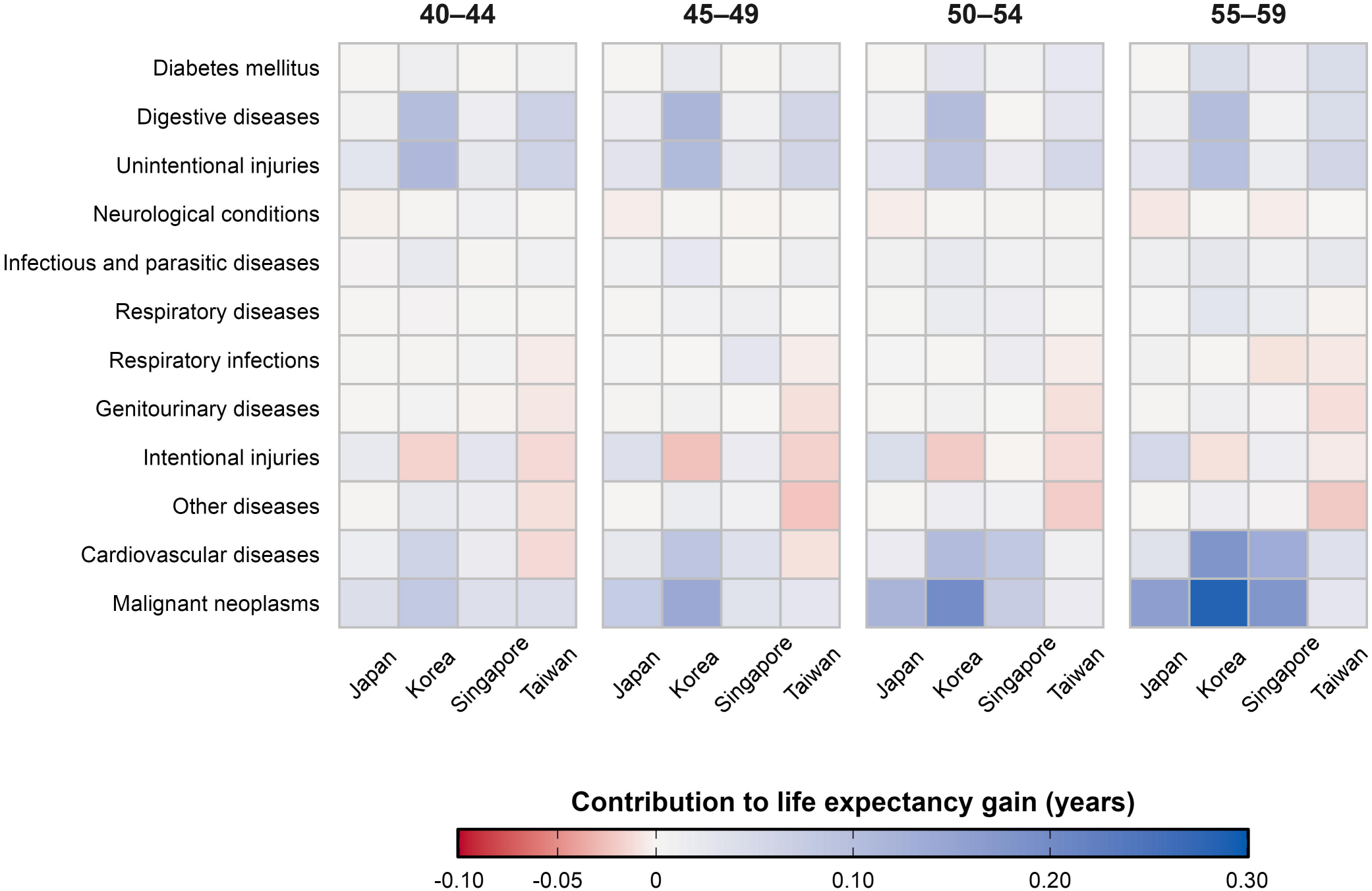
Age- and cause-specific contributions to life expectancy change among men aged 40–59 between 2000 and 2019. Colours represent the magnitude of contribution (in years) to life expectancy changes. Causes of death on the y-axis are ordered descending by the difference between Taiwan’s contribution and the mean contribution of the three comparator countries, highlighting the diseases where Taiwan’s progress lagged the most. Alt text: A faceted heatmap illustrating age- and cause-specific contributions to life expectancy changes among men aged 40 to 59 between 2000 and 2019. The chart is divided into four panels representing five-year age groups: 40–44, 45–49, 50–54, and 55–59. The horizontal axis within each panel indicates the countries (Japan, Korea, Singapore, and Taiwan), and the vertical axis displays 12 causes of death. A colour gradient represents the contribution to life expectancy gain in years, ranging from red (negative contribution, down to -0.10) to white (zero) and blue (positive contribution, up to 0.30). Korea consistently exhibits the strongest positive contributions (darkest blue), particularly for malignant neoplasms and cardiovascular diseases across the older age groups. Taiwan displays overall paler shades, indicating smaller positive contributions, and features distinct negative contributions (light red) from intentional injuries and other diseases.

### Subnational heterogeneity in life expectancy

Taiwan’s county-level distribution was shifted toward lower values for both sexes (**Figure 4**), indicating that Taiwan’s lower life expectancy was not confined to a few regions. The highest female life expectancy observed in Taiwan (85.8 years, 95% CI: 85.4–86.3) was lower than the lowest in Japan (86.6 years, 95% CI: 86.1–86.8) but higher than the lowest in Korea (85.0 years, 95% CI: 84.5–85.4). Among males, the range in Taiwan was 9.36 years (95% CI: 8.41–10.30), compared with 3.97 years in Japan and 3.07 years in Korea, and the interquartile range was 2.28 years (95% CI: 1.84–2.69), compared with 0.79 (95% CI: 0.64–0.94) and 1.01 (95% CI: 0.58–1.33); Taiwan’s distribution also had a pronounced lower tail, with the lowest county life expectancy at 71.7 years (95% CI: 70.7–72.6), compared with 78.8 (95% CI: 78.4–79.1) years in the lowest-ranked Japanese prefecture. Among females, the interquartile range in Taiwan (1.42 years, 95% CI: 1.02–1.90) was about twice that in Japan (0.62) and Korea (0.67), and the range was also wider (4.31 vs 2.13 and 3.06 years), indicating greater dispersion across the distribution in addition to a low tail (**Supplementary Table S7**). Overall findings were robust in sensitivity analyses using WHO GHE data for Taiwan in place of the national death registry (**Supplementary Text S1**).

**Figure 4.**
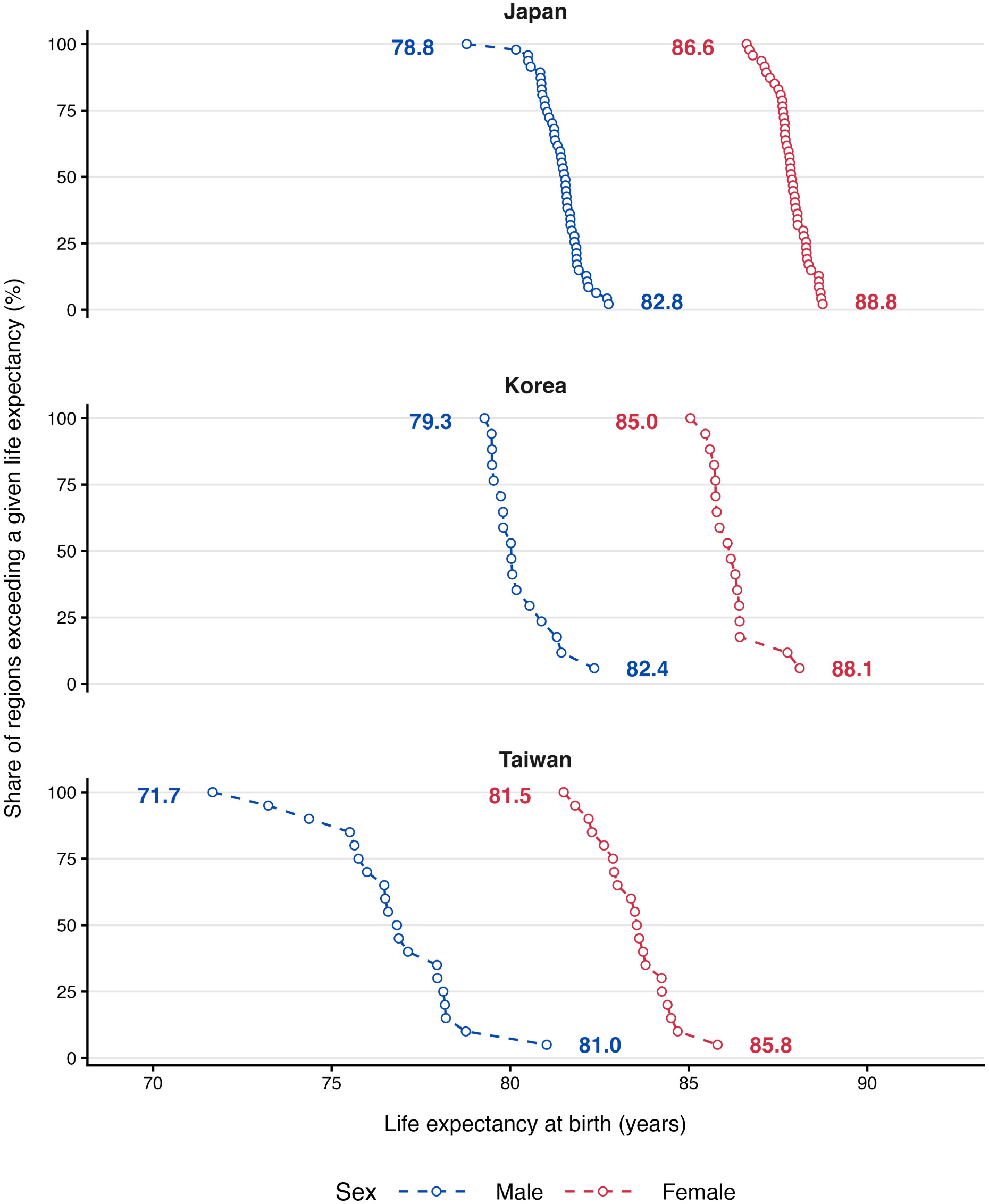
Subnational distribution of life expectancy in 2019. Complementary cumulative distribution function of subnational life expectancy at birth, 2019. Each point on the curve represents the life expectancy value and the corresponding proportion of subnational regions that achieved or exceeded a given life expectancy threshold. Labels show the highest and lowest subnational life expectancy values within each country. 95% confidence intervals for each region and for the distribution summaries are given in **Supplementary Table S7**. Alt text: A three-panel line chart illustrating the complementary cumulative distribution function of subnational life expectancy at birth across Japan, Korea, and Taiwan in 2019. The horizontal axis indicates life expectancy in years (ranging from 70 to 95), and the vertical axis displays the percentage of regions exceeding a given life expectancy (0 to 100%). Within each panel, two curves represent males (blue dashed line) and females (red dashed line). For all three countries, the female curves are positioned to the right of the male curves, indicating consistently higher life expectancy. Japan and Korea exhibit steep, tightly clustered curves, reflecting lower geographic variation. In contrast, Taiwan’s curves are shifted to the left and demonstrate a noticeably wider dispersion with a longer tail, particularly among males (reaching a low of 71.7 years), indicating greater subnational inequality.

## Discussion

In this comparative analysis of four high-income Asian populations, Taiwan experienced smaller gains in life expectancy between 2000 and 2019 than Korea and Singapore. Age- and cause-specific decomposition showed that relatively limited improvements in cardiovascular and cancer mortality contributed to this difference, with particularly modest gains among Taiwanese men aged 40–59 years. Complementary subnational analyses revealed a wider distribution of life expectancy across Taiwanese counties than across administrative regions in Japan and Korea in 2019. Together, these findings highlight distinct dimensions of uneven survival progress in high-income Asian societies.

In most country-sex groups, reductions in cardiovascular disease and malignant neoplasm mortality were the dominant contributors to life expectancy gains, underscoring the central role of chronic disease prevention and management in extending longevity. Korea and Singapore achieved particularly large gains through substantial reductions in cardiovascular mortality, whereas Taiwan experienced comparatively smaller improvements in both cardiovascular disease and malignant neoplasms despite notable progress in liver cancer mortality. The marked decline in liver cancer mortality likely reflects the impact of Taiwan’s universal hepatitis B vaccination programme together with expanded access to antiviral treatment for chronic hepatitis B and C^21^, illustrating the sustained population health benefits of integrated prevention and treatment strategies.

A recent comparative analysis of 34 Asian countries similarly identified Taiwan as having slower improvements in life expectancy than neighbouring high-income countries, supporting the overall robustness of our findings^22^. However, our study extends these observations in several important respects. First, by jointly decomposing life expectancy gains by age and cause of death, we identified particularly limited improvements among Taiwanese men aged 40–59 years, especially in mortality from cardiovascular diseases and malignant neoplasms. Second, our subnational analysis demonstrated that Taiwan’s lower life expectancy in 2019 was evident across counties rather than confined to a few regions, and that its geographic inequalities were wider than in Japan and Korea. Finally, using Taiwan’s national mortality registry, we found substantially larger contributions of liver cancer mortality reduction to life expectancy gains than analyses based on WHO Global Health Estimates. Comparison of the underlying mortality trends suggests that this discrepancy reflects differences in modelled mortality estimates rather than the decomposition approach itself (**Supplementary Figures S4** and **S5**). These findings highlight the complementary value of high-quality national mortality registries for country-specific policy analyses while reinforcing that the overall conclusions regarding Taiwan’s slower progress remain consistent across data sources.

Taiwan’s smaller reductions in cardiovascular mortality are ecologically consistent with slower improvements in cardiometabolic risk factors: age-standardised systolic blood pressure declined less than in Japan and Korea, while obesity and diabetes became increasingly prevalent^23–25^. These trends may have attenuated cardiovascular gains despite near-universal health insurance coverage.

Beyond major non-communicable diseases, differences in injury-related mortality also contributed to regional divergence. Unintentional injuries ranked as the third-largest contributor to male life expectancy gains in Korea and emerged as the largest single contributor among males in Taiwan, where deaths from this cause fell by approximately one third between 2000 and 2019. We did not attribute this decline to specific injury mechanisms, because Taiwan’s transition from the Ninth to the Tenth Revision of the International Classification of Diseases (ICD-9 to ICD-10) in 2008 produced a marked discontinuity in the distribution of deaths across injury subcategories while leaving the total largely unaffected (**Supplementary Text S1**). Road-safety measures introduced over this period, including the motorcycle-helmet law and the successive tightening of drunk-driving penalties, have been associated with reduced injury mortality in dedicated evaluations, although our data cannot resolve their contribution^26,27^. Intentional injuries reduced life expectancy gains in Korea and Taiwan for both sexes. This reflects a regional public health challenge, as both countries persistently experience suicide rates that are notably higher than the average among high-income Western countries, highlighting ongoing gaps in mental health and suicide prevention^28^. In contrast, Japan and Singapore saw modest life expectancy gains in intentional injuries, reflecting regional differences and the need for sustained investment in prevention strategies.

Neurological conditions showed a distinct pattern in Japan, contributing negatively to life expectancy gains. As the world’s most aged society, Japan’s experience serves as a critical harbinger for other East Asian countries approaching super-aged status^29^. Because the decomposition is based on age-specific mortality rates, this pattern does not simply reflect Japan’s older age structure. Rather, it indicates that age-specific mortality attributed to dementia and other neurological diseases increased during the study period, particularly at the oldest ages. Greater survival into very late life, including improved survival from cardiovascular diseases, may additionally expand the population at highest biological risk of neurodegeneration. At the same time, improved diagnostic recognition and evolving cause-of-death certification practices have also increased the likelihood that dementia is recorded as the underlying cause of death^30^. Japan’s experience highlights the urgent need for stronger long-term care and end-of-life management for the oldest-old population.

Females gained more than males from reductions in cardiovascular disease and diabetes, possibly reflecting greater engagement with preventive care, such as better hypertension control, and lower exposure to tobacco and alcohol consumption^23,31^. By contrast, male gains were more constrained by injury-related mortality. Adults aged 15–39 years contributed 0.68 years to the life expectancy gain among Taiwanese males, mostly from reduced unintentional injury mortality (0.47 years), partly offset by a negative contribution from intentional injuries (−0.07 years). In contrast, gains at ages 40–59 years were limited by restricted progress in cardiovascular and cancer mortality and negative contributions from intentional injuries, consistent with high suicide risk among young and middle-aged men in Taiwan^32^. Improving survival in this group will require better cardiovascular risk-factor control, earlier cancer prevention and detection, and injury and suicide prevention.

Our subnational analysis further shows that beyond national trends, Taiwan also had wider geographic inequalities in life expectancy than Japan and Korea. The long tail among males indicates a subset of high-risk counties with substantially lower life expectancy than the rest of the country, and female life expectancy was also more dispersed than in Japan and Korea. While subnational heterogeneity in Taiwan has been documented previously, our comparative analysis highlights that lower life expectancy in disadvantaged areas is a more pronounced concern for Taiwan than for Japan and Korea^19^. This pattern points to a further limitation of Taiwan’s current health system: geographically clustered health risks, such as regional disparities in socioeconomic factors, occupational hazards, or access to high-quality health care in rural disadvantaged areas, are not readily offset by financial coverage alone.

These findings extend beyond Taiwan. The four countries are among the most rapidly ageing societies globally^3–5^, and their experience suggests that broad financial coverage is an essential foundation but is insufficient on its own to sustain gains in life expectancy. This experience is directly relevant to other countries in the Western Pacific region that are ageing rapidly while still consolidating their health systems, and to European countries, where gains in life expectancy have also slowed since 2011 despite broad health coverage, after decades in which reductions in cardiovascular disease and cancer mortality drove most improvements^33^.

Future progress will depend on effective prevention and long-term control of non-communicable diseases, particularly among working-age adults, together with mental health and reduced geographic inequalities, consistent with the Lancet Commission on Investing in Health 3.0^1^. For Taiwan, this requires stronger prevention-oriented primary care, cardiometabolic risk-factor control, and targeted interventions for disadvantaged populations.

This study has several strengths. We used Taiwan’s national death registry with near-complete coverage, harmonised causes of death to a common classification, applied identical life-table and decomposition methods across countries, quantified subnational uncertainty by Monte Carlo simulation, and confirmed the main findings using an alternative data source. This study also has several limitations. First, decomposition is descriptive and does not establish causality. Second, mortality above age 85 was extrapolated from ages 70–84, so changes at the oldest ages partly reflect trends at younger old ages and may obscure dynamics among the oldest old, particularly in Japan. Third, life expectancy does not capture the burden of morbidity, and injury subcategories in Taiwan were not interpreted because of the 2008 ICD transition (**Supplementary Text S1**). Fourth, data sources, subnational estimation methods, and administrative units differed across countries; Singapore had no subnational analysis; confidence intervals were not estimated for national decomposition, and subnational intervals reflect stochastic variation only; and the subnational comparison is cross-sectional (2019). Finally, the risk-factor comparisons are ecological.

## Conclusions

Taiwan’s slower improvements in life expectancy between 2000 and 2019 reflected constrained progress in cardiovascular and cancer mortality, with particularly limited progress among midlife men, and Taiwan also had wider geographic inequalities in life expectancy than Japan and Korea. By integrating comparative decomposition with subnational analyses, this study identifies the age groups and causes of death underlying Taiwan’s slower progress and the geographic dimension of its survival disadvantage. These findings provide an evidence base for prioritising future health policies in Taiwan and other rapidly ageing high-income societies.

## Acknowledgments

The authors thank Dr Dean Jamison for his insightful guidance and conceptual discussions, and Dr Young-Ho Khang for his valuable comments and constructive feedback on an earlier draft of this manuscript.

AI tools (Claude, Anthropic) were used solely to improve readability and English grammar. The authors reviewed all edited text and take full responsibility for the final content.

## Funding

This work was supported by the National Taiwan University Core Consortiums and Competitiveness Programs [NTU-CC-115L893201]. The funder had no role in study design, data collection, data analysis, data interpretation, writing of the report, or the decision to submit the manuscript.

## Conflicts of interest

The authors declare no conflicts of interest.

## Declarations

## Ethics approval and consent to participate

The analysis of aggregated, de-identified mortality data from Taiwan was approved by the Research Ethics Committee of National Taiwan University (Reference number: 202210HM011). All other data for Japan, Korea, and Singapore were obtained from publicly available aggregated sources (WHO Global Health Estimates, the Excess and Exiguous Deaths in Japan dashboard, and the Korean Statistical Information Service) and contained no individual-level identifiable information.

## Data availability

The analysis code, the input data for Japan, Korea, and Singapore, the aggregated Taiwan deaths by cause, age, sex, and year harmonised to WHO GHE causes, the national and subnational life tables and decomposition results, and the simulation draws used to estimate confidence intervals are available at https://github.com/jingzhong1011/CIHTaiwan.

Township-level death and population data for Taiwan, used to estimate county-level life expectancy, are third-party data held by the Ministry of Health and Welfare, Taiwan, and cannot be shared publicly by the authors under the data-use agreement; the resulting county-level life expectancy estimates are included in the repository, and researchers who meet the criteria for access may request the underlying data from the Health and Welfare Data Science Center, Ministry of Health and Welfare, Taiwan.

WHO Global Health Estimates for Japan, Korea, and Singapore are available from https://www.who.int/data/global-health-estimates. Prefecture-level mortality data for Japan are available from the Excess and Exiguous Deaths in Japan dashboard (https://exdeaths-japan.org/en/), and province-level data for Korea from the Korean Statistical Information Service (https://kosis.kr/eng/).

## Authors’ contributions

JZW conceptualised the study, curated the data, conducted the formal analysis, validated the results, created the visualisations, and wrote the original draft of the manuscript. SN contributed to data curation and provided resources. AYC and HHL contributed to conceptualisation, validation, and supervision. HHL acquired funding for the research. JZW, SN, AYC, and HHL critically reviewed and edited the manuscript. All authors read and approved the final manuscript. HHL is the guarantor of this work.

## Key points

- Taiwan has near-universal health insurance, yet its life expectancy between 2000 and 2019 rose more slowly than in Korea and Singapore and remained below that of Japan.
- Taiwan’s slower gains reflected smaller reductions in cardiovascular and cancer mortality, with particularly limited progress among men aged 40–59 years.
- Geographic inequalities in life expectancy were wider in Taiwan than in Japan and Korea, with a long lower tail among male counties.
- Universal financial coverage alone is insufficient to sustain survival gains in ageing societies; policies should prioritise chronic disease prevention and control, suicide prevention, and disadvantaged areas.

## Supplementary material legend

Supplementary Text S1. Data preprocessing details and validation of Taiwan cause-of-death data.

Supplementary Text S2. Arriaga’s decomposition method.

Supplementary Table S1. Demographic, socioeconomic, and risk factor characteristics of Japan, Korea, Singapore, and Taiwan, 2019.

Supplementary Table S2. Table of Garbage Codes (GCs).

Supplementary Table S3. Mapping of Taiwan cause-of-death categories to WHO Global Health Estimates (GHE) cause groups.

Supplementary Table S4. Cause-specific contributions (years) to life expectancy gains, 2000–2019, by sex.

Supplementary Table S5. Malignant Neoplasm contributions (years) to life expectancy gains, 2000–2019, by sex.

Supplementary Table S6. Age contributions (years) to life expectancy gains, 2000–2019, stratified by sex.

Supplementary Table S7. Summary statistics of subnational life expectancy by country and sex, 2019.

Supplementary Figure S1. Life expectancy at birth (years) trend from 2000 to 2019, stratified by sex.

Supplementary Figure S2. Top ten cancer contributions to life expectancy change between 2000 and 2019, stratified by sex.

Supplementary Figure S3. Age-specific percentage contribution to life expectancy changes between 2000 and 2019, stratified by sex.

Supplementary Figure S4. Comparison of liver-related mortality trend in Taiwan: WHO GHE estimates versus Taiwan national death registration data.

Supplementary Figure S5. Comparison of cause-specific mortality trend in Taiwan: WHO GHE estimates versus Taiwan national death registration data by sex.

## Notes

### Competing Interest Statement

The authors have declared no competing interest.

