## Supplementary Material for "Uneven progress in survival across high-income Asia: a comparative analysis of age, cause, and geographic inequalities"

### **Supplementary Text S1:** Data preprocessing details and validation of Taiwan cause-of-death data.

#### Data harmonisation and garbage code redistribution

To ensure cross-national comparability, Taiwan’s primary mortality data underwent a rigorous harmonisation process. Causes of death were coded according to the International Classification of Diseases, Ninth Revision (ICD-9) up to 2007, and the Tenth Revision (ICD-10) from 2008 onward. Consistent with Global Burden of Disease (GBD) practices, we categorised garbage codes into 35 (ICD-9) and 41 (ICD-10) groups (**Supplementary Table S2**) and applied a redistribution model based on a naïve Bayes classifier to reassign ill-defined causes of death to valid categories[1,2]. This procedure enhances internal validity, although Taiwan’s death registration system already achieves >99% completeness and covers the entire population. After redistribution, deaths were aggregated into five-year age groups (including 0–27 days, 1–11 months, 1–4 years, and subsequent intervals up to 85+ years) and reclassified according to the WHO cause-of-death framework (**Supplementary Table S3**). The harmonised dataset was then merged with those from Japan, Korea, and Singapore for comparative analyses.

Taiwan adopted ICD-10 for cause-of-death coding in 2008. Although the total number of injury deaths followed a smooth declining trend across this transition, the distribution across injury subcategories shifted abruptly between 2007 and 2008. For instance, recorded road injury deaths increased approximately threefold for both sexes, accompanied by a simultaneous and substantial drop in deaths attributed to other unintentional injuries and drowning. A bridge-coding study of Taiwanese deaths under both revisions documented comparability ratios exceeding 2.0 for several specific external causes[3]. Consequently, we restricted our interpretation to aggregated injury cause groups, which remained unaffected by this diagnostic redistribution, and refrained from attributing observed mortality changes to specific injury mechanisms.

#### Validation of data comparability and choice of primary source

After harmonisation, we evaluated the comparability of our processed national data against the WHO Global Health Estimates (GHE) database. We observed that mortality trends for liver-related diseases in the GHE database diverged substantially from those in Taiwan’s national death registration system. In particular, cirrhosis mortality was markedly underestimated in GHE data, especially among older ages. Similarly, liver cancer mortality in GHE showed an abrupt rise in 2008, a plateau until 2016, and an abrupt fall in 2017, whereas the registry showed steadily declining rates at ages 50–74 years and rising rates at 80 years and older (**Supplementary Figure S4**). Given that liver cancer and chronic liver disease are major causes of death in Taiwan, these discrepancies raise important methodological concerns.

Beyond liver-related diseases, minor discrepancies were also observed across some major cause groups (**Supplementary Figure S5**). Cardiovascular diseases and respiratory diseases were consistently underestimated in older age groups in the GHE data, whereas mortality from respiratory infections and neurological conditions (particularly among older women) was overestimated. Despite these cause-specific differences, the overall all-cause mortality trends remained broadly similar between the two data sources, suggesting that discrepancies arise primarily from cause redistribution and modelling assumptions rather than from differences in total mortality levels. Therefore, we relied on Taiwan’s national death registration data, which provide complete population coverage, to ensure that the mortality trends reflect the true local epidemiologic context.

Note that the direction of this preference is not uniform across causes. Because the GHE estimates are modelled, they smooth over the 2008 coding transition described above, and the contribution of road injury to the life expectancy change differs in sign between the two sources. We therefore relied on the registry for cause-specific analyses generally, while confining injury results to the aggregated cause groups.

#### Sensitivity analysis using GHE data

To evaluate the impact of this data source heterogeneity, we conducted a sensitivity analysis by reestimating the decomposition for Taiwan using the WHO GHE database. The macro-level conclusion regarding the particularly limited gains among midlife males in Taiwan remained robust when using the GHE data. This consistency is expected, as the WHO GHE database inherently utilises Taiwan’s national death registration data as its primary input before applying its own harmonisation processes. While the overall limited gains were robust, the cause-specific attributions within this midlife demographic varied slightly due to GHE’s redistribution algorithms. Most notably, using the GHE data substantially underestimated the positive contributions from reductions in liver cancer (0.02 vs 0.17 years among men aged 40–59 years), whereas contributions from cirrhosis were similar between the two sources (0.17 vs 0.18 years). Consequently, applying the GHE data would obscure the genuine reduction in liver cancer mortality that Taiwan achieved through its nationwide *hepatitis B* and *C* antiviral therapy programmes. This sensitivity analysis confirms that our core finding regarding the constrained survival progress among Taiwanese males in midlife is robust and not an artefact of data selection.

### **Supplementary Text S2:** Arriaga’s decomposition method.

#### Age-specific decomposition

Subgroups $A$ and $B$ denote the populations under comparison, with the aim of decomposing the difference in life expectancy at birth into age- and cause-specific mortality contributions.

Let $e_x$ denote the life expectancy at age $x$, $l_x$ as the number of survivors at age $x$, $l_0$ as the life table radix (100,000), and ${}_nL_x$ as the total number of person-years lived contributed by those alive and those who died between ages group $(x, x+n]$. The difference in life expectancy between the subgroups can be expressed as the sum of age-specific contribution:

$$DE_x = \frac{l_x^A}{l_0} \cdot (\frac{{}_nL_x^B}{l_x^B} - \frac{{}_nL_x^A}{l_x^A})$$

$$IE_x = \frac{e_{x+n}^B}{l_0} \cdot (l_x^A \cdot \frac{l_{x+n}^B}{l_x^B} - l_{x+n}^A)$$

$${}_nC_x = DE_x + IE_x$$

This formulation separates the contribution of mortality change at age $x$ into two components: (1) direct effect: changes in the number of person-years lived within the age interval, and (2) indirect effect: changes in the number of survivors to older ages[4]. We set the indirect effect of open-ended age group (age group 85+) as zero. The sum of age-specific contributions equals the total difference in life expectancy at birth. For the open-ended age group, the mortality rates used in the cause allocation were the life-table death rates (survivors at age 85 divided by person-years lived above 85) rather than the crude death rates, so that cause-specific contributions are consistent with the extrapolated closure of the life table.

#### Age-cause-specific decomposition

To further partition these contributions by cause of death, we adopted a proportional allocation approach:

$${}_nC_x^i = {}_nC_x \left[ \frac{{}_nR_x^{i,B} \times {}_nm_x^B - {}_nR_x^{i,A} \times {}_nm_x^A}{{}_nm_x^B - {}_nm_x^A} \right]$$

where ${}_{n}R_{x}^{i}$ is the mortality between ages group $(x, x+n]$ due to cause $i$ and ${}_{n}m_{x}$ is the all-cause mortality rate in the same interval. This procedure distributes the total age-specific contribution into cause-specific components according to their share in mortality change. Summing across all ages and causes yields the overall difference in life expectancy between the two subgroups.

#### Application in this study

In this study, the decomposition framework was applied to temporal decomposition of within-country changes. To quantify the drivers of life expectancy improvement from 2000 to 2019 for each country, we defined the baseline population (Subgroup $A$) as the life table parameters in the year 2000, and the comparison population (Subgroup $B$) as those in the year 2019. Consequently, positive contributions indicate life years gained due to mortality reductions over the two decades. The use of harmonised cause-of-death inputs minimises artefactual variations arising from differing classification practices.

### **Supplementary Table S1:** Demographic, socioeconomic, and risk factor characteristics of Japan, Korea, Singapore, and Taiwan, 2019.

Population size and the percentage of the total population by age group were obtained from the United Nations Population Division[5]. Gross domestic product (GDP) per capita (current prices) was extracted from the International Monetary Fund (IMF) World Economic Outlook database[6]. Government domestic health spending was sourced from the WHO Global Health Expenditure Database for Japan, the Republic of Korea, and Singapore[7], and from the National Health Expenditure, Ministry of Health and Welfare, Taiwan, for Taiwan-specific data[8]. Age-standardised prevalences of risk factors were sourced from the Institute for Health Metrics and Evaluation (IHME)[9,10].

| | **Japan** | **Korea** | **Singapore** | **Taiwan** |
| --- | --- | --- | --- | --- |
| **Population** | 126,699,424 | 51,767,844 | 5,669,563 | 23,674,138 |
| **GDP per capita, current prices (PPP, international dollars)** | 45,546 | 44,740 | 103,181 | 55,078 |
| **Year of population-wide health insurance** | 1961 | 1989 | 1990 (MediShield) | 1995 |
| **Current health expenditure (% of GDP)** | 10.97 | 7.69 | 4.41 | 7.01 |
| **Domestic general government health expenditure (GGHE-D%CHE)** | 84.0 | 57.6 | 51.8 | 56.5 |
| **Population ≥ 65 (%)** | 28.6 | 15.1 | 11.0 | 15.1 |
| **Age-standardised smoking prevalence (%)** | 21.9 | 24.5 | 13.9 | 22.2 |
| **Age-standardised adult obesity prevalence (%)** | 5.5 | 5.1 | 14.8 | 15.4 |

Abbreviations: GDP = Gross Domestic Product; PPP = Purchasing Power Parity; CHE = Current Health Expenditure.

Note: Taiwan: public sector (government and National Health Insurance) shares of national health expenditure.

**Supplementary Table S2:** Table of Garbage Codes (GCs)

| GC | ICD-9 | ICD-10 |
| --- | --- | --- |
| **1** | unspecified cause in infectious disease chapter | correction for hidden of HIV |
| **2** | ill-defined death in Mental disorder chapter | ill-defined death in infectious disease chapter |
| **3** | ill-defined death in disorders of nervous system chapter | ill-defined death in Blood, endocrine chapter |
| **4** | ill-defined death in H chapter | ill-defined death in Mental disorder chapter |
| **5** | ill-defined death in digestive diseases chapter | ill-defined death in disorders of nervous system chapter |
| **6** | ill-defined death in skin diseases chapter | ill-defined death in sense organ diseases chapter |
| **7** | impossible underlying causes of death | ill-defined death in digestive diseases chapter |
| **8** | ill-defined death in urogenital and kidney diseases chapter | ill-defined death in skin diseases chapter |
| **9** | ill-defined death in R chapter | ill-defined death in musculoskeletal disorders chapter |
| **10** | ill-defined death in Z, U chapter | ill-defined death in urogenital and kidney diseases chapter |
| **11** | unspecified cause in infectious disease chapter | ill-defined death in R chapter |
| **12** | unspecified cause in Cancer chapter | ill-defined death in Z and U chapter |
| **13** | unspecified cause in Nutritional, metabolic, endocrine and blood disorder chapter | Immediate cause |
| **14** | unspecified cause in Mental and nervous system disorders chapter | unspecified cause in infectious disease chapter |
| **15** | unspecified cause in cardiovascular and circulatory diseases chapter | unspecified cause in Cancer chapter |
| **16** | unspecified cause in injuries chapter | unspecified cause in Nutritional, metabolic, endocrine and blood disorder chapter |

| | | |
|---|---|---|
| **17** | injury with undetermined intent | unspecified cause in Mental and nervous system disorders chapter |
| **18** | unspecified cause in respiratory diseases chapter | unspecified cause in cardiovascular and circulatory diseases chapter |
| **19** | unspecified cause in digestive diseases chapter | unspecified cause in injuries chapter |
| **20** | unspecified cause in urogenital and kidney diseases chapter | injury with undetermined intent |
| **21** | unspecified cause in maternal diseases chapter | injury with unknown factor or intent |
| **22** | unspecified cause in congenital and neonatal diseases chapter | unspecified cause in respiratory diseases chapter |
| **23** | hypertension and Atherosclerosis | unspecified cause in digestive diseases chapter |
| **24** | intermediate - central nervous system | unspecified cause in Skin diseases chapter |
| **25** | intermediate - other CVD | unspecified cause in musculoskeletal disorders chapter |
| **26** | intermediate - fluid, electrolyte | unspecified cause in urogenital and kidney diseases chapter |
| **27** | intermediate - digestive system | unspecified cause in maternal diseases chapter |
| **28** | inter-Heart Failure, pulmonary embolism | unspecified cause in congenital and neonatal diseases chapter |
| **29** | intermediate Kidney and urology | hypertension and Atherosclerosis |
| **30** | intermediate - in musculoskeletal disorders | intermediate - central nervous system |
| **31** | intermediate - other | intermediate - other CVD |
| **32** | intermediate - respiratory | intermediate - fluid, electrolyte |
| **33** | intermediate - septicaemia | intermediate - digestive system |
| **34** | special signs | inter-Heart Failure, pulmonary embolism |
| **35** | stroke unspecified | intermediate Kidney and urology |
| **36** | | intermediate - in musculoskeletal disorders |
| **37** | | intermediate - other |

| | | |
|---|---|---|
| **38** | | intermediate - respiratory |
| **39** | | intermediate - septicaemia |
| **40** | | special signs |
| **41** | | stroke unspecified |

Abbreviations: GC = Garbage Code; ICD-9 = International Classification of Diseases, Ninth Revision; ICD-10 = International Classification of Diseases, Tenth Revision.

#### **Supplementary Table S3:** Mapping of Taiwan cause-of-death categories to WHO Global Health Estimates (GHE) cause groups

Taiwan cause-of-death records were assigned to Global Burden of Disease cause categories using the ICD-10 to cause assignment listed in the analytical code, and those categories were then aggregated to the WHO GHE level-3 and level-2 cause groups shown below. Garbage codes were redistributed before this assignment (**Supplementary Table S2**). ICD-10 blocks are the principal three-character blocks feeding each group and are not an exhaustive listing; "others" indicates additional non-contiguous blocks.

| WHO GHE cause group | GHE level-3 codes | GHE level-3 causes included | Principal ICD-10 blocks | Reported separately in Figures 1 and 3 |
|---|---|---|---|---|
| **Infectious and parasitic diseases** | 30–370 | Tuberculosis; STDs excluding HIV; HIV/AIDS; Diarrheal diseases; Childhood-cluster diseases; Meningitis; Encephalitis; Hepatitis; Parasitic and vector diseases; Intestinal nematode infections; Leprosy; Other infectious diseases | A00–A28; A32–A39; A50–A58; A77–A96; B00–B06; B15–B17; others | Yes |
| **Respiratory infections** | 390–410 | Lower respiratory infections; COVID-19; Upper respiratory infections; Otitis media | J00–J06; J09–J16; others | Yes |
| **Maternal conditions** | 420 | Maternal conditions | O00–O07; O09–O16; O20–O26; O28–O36; O40–O48; O60–O77; others | Combined into “Other diseases” |
| **Neonatal conditions** | 500–530 | Preterm birth complications; Birth asphyxia and birth trauma; Neonatal sepsis and infections; Other neonatal conditions | P00–P05; P07–P15; P19–P22; P24–P29; P50–P61; P70–P72; others | Combined into “Other diseases” |

| | | | | |
|---|---|---|---|---|
| **Nutritional deficiencies** | 550–590 | Protein-energy malnutrition; Iodine deficiency; Vitamin A deficiency; Iron-deficiency anaemia; Other nutritional deficiencies | D50–D53; E00–E02; E40–E46; E50–E61; others | Combined into “Other diseases” |
| **Malignant neoplasms** | 620–780 | Mouth and oropharynx cancers; Oesophagus cancer; Stomach cancer; Colon and rectum cancers; Liver cancer; Pancreas cancer; Trachea, bronchus, lung cancers; Melanoma and other skin cancers; Breast cancer; Cervix uteri cancer; Corpus uteri cancer; Ovary cancer; Prostate cancer; Testicular cancer; Kidney cancer; Bladder cancer; Brain and nervous system cancers; Gallbladder and biliary tract cancer; Larynx cancer; Thyroid cancer; Mesothelioma; Lymphomas, multiple myeloma; Leukaemia; Other malignant neoplasms | C00–C25; C30–C34; C37–C41; C43–C45; C47–C58; C60–C75; others | Yes |
| **Other neoplasms** | 790 | Other neoplasms | D45–D47; others | Combined into “Other diseases” |
| **Diabetes mellitus** | 800 | Diabetes mellitus | E10–E14; others | Yes |
| **Endocrine, blood, immune disorders** | 811–814 | Thalassemia; Sickle cell disorders and trait; Other haemoglobinopathies and haemolytic anaemias; Other endocrine, blood and immune disorders | D55–D57; D66–D78; E03–E07; E20–E34; E65–E68; E70–E85; others | Combined into “Other diseases” |
| **Mental and substance** | 830–930 | Depressive disorders; Bipolar disorder; Schizophrenia; Alcohol use disorders; Drug use disorders; | D58–D60; F10–F16; | Combined into |

| | | | | |
|---|---|---|---|---|
| **use disorders** | | Anxiety disorders; Eating disorders; Autism and Asperger syndrome; Childhood behavioural disorders; Idiopathic intellectual disability; Other mental and behavioural disorders | F18–F20; F31–F33; others | “Other diseases” |
| **Neurological conditions** | 950–1010 | Alzheimer disease and other dementias; Parkinson disease; Epilepsy; Multiple sclerosis; Migraine; Non-migraine headache; Other neurological conditions | F00–F03; G10–G13; G23–G26; G35–G37; G70–G73; others | Yes |
| **Sense organ diseases** | 1030–1090 | Glaucoma; Cataracts; Uncorrected refractive errors; Macular degeneration; Other vision loss; Other hearing loss; Other sense organ disorders | H05 | Combined into “Other diseases” |
| **Cardiovascular diseases** | 1110–1160 | Rheumatic heart disease; Hypertensive heart disease; Ischaemic heart disease; Stroke; Cardiomyopathy, myocarditis, endocarditis; Other circulatory diseases | I05–I09; I20–I25; I30–I43; I60–I73; I77–I83; I86–I89; others | Yes |
| **Respiratory diseases** | 1180–1200 | Chronic obstructive pulmonary disease; Asthma; Other respiratory diseases | J30–J35; J37–J39; J41–J46; J60–J63; J65–J68; others | Yes |
| **Digestive diseases** | 1220–1250 | Peptic ulcer disease; Cirrhosis of the liver; Appendicitis; Gastritis and duodenitis; Paralytic ileus and intestinal obstruction; Inflammatory bowel disease; Gallbladder and biliary diseases; Pancreatitis; Other digestive diseases | K22–K29; K35–K38; K40–K42; K44–K46; K50–K52; K55–K62; others | Yes |

| | | | | |
|---|---|---|---|---|
| **Genitourinary diseases** | 1270–1320 | Kidney diseases; Benign prostatic hyperplasia; Urolithiasis; Other urinary diseases; Infertility; Gynaecological diseases | N00–N08; N10–N13; N20–N23; N25–N32; N43–N53; N75–N77; others | Yes |
| **Skin diseases** | 1330 | Skin diseases | L00–L05; L10–L14; others | Combined into “Other diseases” |
| **Musculoskeletal diseases** | 1350–1390 | Rheumatoid arthritis; Osteoarthritis; Gout; Back and neck pain; Other musculoskeletal disorders | M00–M03; M05–M09; M30–M32; M34–M36; M40–M43; M80–M82; others | Combined into “Other diseases” |
| **Congenital anomalies** | 1410–1460 | Neural tube defects; Cleft lip and cleft palate; Down syndrome; Congenital heart anomalies; Other chromosomal anomalies; Other congenital anomalies | Q00–Q07; Q10–Q18; Q20–Q28; Q30–Q45; Q50–Q56; Q63–Q87; others | Combined into “Other diseases” |
| **Oral conditions** | 1480–1502 | Dental caries; Periodontal disease; Edentulism; Other oral disorders | None assigned | Combined into “Other diseases” |
| **Sudden infant death** | 1505 | Sudden infant death syndrome | R95 | Combined into |

| | | | | |
|---|---|---|---|---|
| **syndrome** | | | | “Other diseases” |
| **Unintentional injuries** | 1530–1590 | Road injury; Poisonings; Falls; Fire, heat and hot substances; Drowning; Exposure to mechanical forces; Natural disasters; Other unintentional injuries | T36–T50; V00–V88; V90–V98; W00–W46; W49–W62; W64–W70; others | Yes |
| **Intentional injuries** | 1610–1630 | Self-harm; Interpersonal violence; Collective violence and legal intervention | U00–U03; X60–X64; X66–X83; X93–X95; Y35–Y38; others | Yes |
| **Other COVID-19 pandemic-related outcomes** | 1700 | Other COVID-19 pandemic-related outcomes | None assigned | Combined into “Other diseases” |

Abbreviations: GBD = Global Burden of Disease; GHE = Global Health Estimates; ICD = International Classification of Diseases; WHO = World Health Organization.

**Supplementary Table S4:** Cause-specific contributions (years) to life expectancy gains, 2000–2019, by sex.

Positive values indicate years of life expectancy gained due to mortality reductions, whereas negative values indicate years lost due to mortality increases.

| **Cause of death** | **Country** | **Male (years)** | **Female (years)** |
|---|---|---|---|
| **Cardiovascular diseases** | Japan | 1.20 | 1.77 |
| | Korea | 2.21 | 3.03 |
| | Singapore | 2.18 | 3.19 |
| | Taiwan | 0.85 | 1.52 |
| **Congenital anomalies** | Japan | 0.06 | 0.05 |
| | Korea | 0.10 | 0.10 |
| | Singapore | 0.08 | 0.06 |
| | Taiwan | 0.15 | 0.16 |
| **Diabetes mellitus** | Japan | 0.03 | 0.03 |
| | Korea | 0.40 | 0.48 |
| | Singapore | 0.16 | 0.26 |
| | Taiwan | 0.42 | 1.09 |
| **Digestive diseases** | Japan | 0.10 | 0.08 |
| | Korea | 0.87 | 0.35 |
| | Singapore | 0.07 | 0.04 |
| | Taiwan | 0.60 | 0.36 |
| **Genitourinary diseases** | Japan | 0.03 | 0.06 |
| | Korea | 0.10 | 0.09 |
| | Singapore | 0.01 | 0.06 |
| | Taiwan | -0.16 | -0.21 |
| **Infectious and parasitic diseases** | Japan | 0.12 | 0.07 |
| | Korea | 0.33 | 0.14 |
| | Singapore | 0.15 | 0.16 |
| | Taiwan | 0.35 | 0.15 |
| **Intentional injuries** | Japan | 0.22 | 0.09 |

| | | | |
|---|---|---|---|
| | Korea | -0.18 | -0.13 |
| | Singapore | 0.21 | 0.16 |
| | Taiwan | -0.12 | -0.08 |
| **Malignant neoplasms** | Japan | 1.16 | 0.47 |
| | Korea | 2.03 | 1.07 |
| | Singapore | 1.66 | 1.01 |
| | Taiwan | 0.55 | 0.54 |
| **Neonatal conditions** | Japan | 0.03 | 0.03 |
| | Korea | 0.11 | 0.11 |
| | Singapore | 0.06 | 0.05 |
| | Taiwan | 0.10 | 0.08 |
| **Neurological conditions** | Japan | -0.26 | -0.49 |
| | Korea | 0.11 | 0.30 |
| | Singapore | 0.00 | 0.00 |
| | Taiwan | -0.05 | -0.08 |
| **Respiratory diseases** | Japan | 0.13 | 0.13 |
| | Korea | 0.55 | 0.55 |
| | Singapore | 0.59 | 0.35 |
| | Taiwan | 0.04 | 0.13 |
| **Respiratory infections** | Japan | 0.55 | 0.66 |
| | Korea | -0.09 | -0.10 |
| | Singapore | 0.10 | 0.09 |
| | Taiwan | -0.07 | -0.04 |
| **Unintentional injuries** | Japan | 0.55 | 0.24 |
| | Korea | 1.29 | 0.59 |
| | Singapore | 0.34 | 0.10 |
| | Taiwan | 0.97 | 0.49 |

| | | | |
| --- | --- | --- | --- |
| **Other diseases** | Japan | 0.03 | 0.05 |
| | Korea | 0.23 | 0.35 |
| | Singapore | 0.11 | 0.06 |
| | Taiwan | -0.05 | 0.13 |

**Supplementary Table S5:** Malignant Neoplasm contributions (years) to life expectancy gains, 2000–2019, by sex.

Positive values indicate years of life expectancy gained due to mortality reductions in the specified cancer site, whereas negative values indicate years lost due to mortality increases.

| Malignant Neoplasm | Country | Male (years) | Female (years) |
| --- | --- | --- | --- |
| **Colon and rectum cancer** | Japan | 0.06 | 0.02 |
| | Korea | 0.04 | 0.07 |
| | Singapore | 0.20 | 0.24 |
| | Taiwan | -0.02 | 0.05 |
| **Gallbladder and biliary tract cancer** | Japan | 0.04 | 0.09 |
| | Korea | 0.05 | 0.05 |
| | Singapore | -0.02 | -0.02 |
| | Taiwan | 0.04 | 0.08 |
| **Larynx cancer** | Japan | 0.01 | 0.00 |
| | Korea | 0.07 | 0.01 |
| | Singapore | 0.06 | 0.01 |
| | Taiwan | 0.02 | 0.00 |
| **Leukaemia** | Japan | 0.03 | 0.02 |
| | Korea | 0.03 | 0.03 |
| | Singapore | 0.06 | 0.03 |
| | Taiwan | 0.02 | 0.04 |
| **Liver cancer** | Japan | 0.33 | 0.15 |
| | Korea | 0.49 | 0.16 |
| | Singapore | 0.23 | 0.05 |
| | Taiwan | 0.33 | 0.11 |
| **Lymphomas, multiple myeloma cancers** | Japan | 0.02 | 0.00 |
| | Korea | 0.02 | -0.01 |
| | Singapore | 0.03 | 0.01 |
| | Taiwan | 0.03 | 0.02 |
| **Mouth and oropharynx cancers** | Japan | 0.00 | 0.00 |
| | Korea | 0.03 | 0.04 |

| | | | |
|---|---|---|---|
| | Singapore | 0.17 | 0.04 |
| | Taiwan | -0.04 | 0.03 |
| **Oesophagus cancer** | Japan | 0.06 | 0.00 |
| | Korea | 0.09 | 0.01 |
| | Singapore | 0.09 | 0.05 |
| | Taiwan | -0.06 | 0.00 |
| **Stomach cancer** | Japan | 0.41 | 0.28 |
| | Korea | 0.66 | 0.43 |
| | Singapore | 0.22 | 0.23 |
| | Taiwan | 0.15 | 0.10 |
| **Trachea, bronchus, lung cancers** | Japan | 0.18 | 0.04 |
| | Korea | 0.43 | 0.15 |
| | Singapore | 0.56 | 0.16 |
| | Taiwan | 0.14 | 0.08 |
| **Other cancers** | Japan | 0.02 | -0.15 |
| | Korea | 0.12 | 0.11 |
| | Singapore | 0.06 | 0.23 |
| | Taiwan | -0.05 | 0.03 |

Causes of death were classified based on the International Classification of Diseases, Tenth Revision (ICD-10) codes as follows: Colon and rectum cancers: C18–C21; Gallbladder and biliary tract cancer: C23–C24; Larynx cancer: C32; Leukaemia: C91–C95; Liver cancer: C22; Lymphomas, multiple myeloma cancer: C81–C90, C96; Mouth and oropharynx cancer: C00–C14; Oesophagus cancer: C15; Stomach cancer: C16; Trachea, bronchus, lung cancers C33–C34; Other cancers: All other malignant neoplasms codes within C00–C97 (excluding C00–C16, C18–C24, C32–C34, and C81–C96).

**Supplementary Table S6:** Age contributions (years) to life expectancy gains, 2000–2019, stratified by sex.

Neonates correspond to age 0–27 days, infants correspond to age 1–11 months, age group 1–4 corresponds to early childhood, and subsequent groups correspond to five-year intervals up to the oldest ages (85+). Positive values indicate years of life expectancy gained, whereas negative values indicate years lost.

| **Age** | **Male** | | | | **Female** | | | |
| --- | --- | --- | --- | --- | --- | --- | --- | --- |
| | Japan | Korea | Singapore | Taiwan | Japan | Korea | Singapore | Taiwan |
| **Neonates** | 0.07 | 0.13 | 0.08 | 0.11 | 0.06 | 0.13 | 0.08 | 0.12 |
| **Infants** | 0.04 | 0.16 | 0.05 | 0.12 | 0.03 | 0.15 | 0.05 | 0.11 |
| **1–4** | 0.05 | 0.05 | 0.04 | 0.10 | 0.03 | 0.05 | 0.03 | 0.11 |
| **5–9** | 0.02 | 0.07 | 0.02 | 0.05 | 0.01 | 0.06 | 0.02 | 0.03 |
| **10–14** | 0.02 | 0.05 | 0.02 | 0.04 | 0.00 | 0.04 | 0.02 | 0.03 |
| **15–19** | 0.07 | 0.11 | 0.04 | 0.11 | 0.02 | 0.05 | 0.04 | 0.04 |
| **20–24** | 0.06 | 0.14 | 0.10 | 0.11 | 0.02 | 0.04 | 0.04 | 0.04 |
| **25–29** | 0.06 | 0.15 | 0.09 | 0.13 | 0.03 | 0.05 | 0.02 | 0.05 |
| **30–34** | 0.07 | 0.18 | 0.10 | 0.15 | 0.03 | 0.07 | 0.04 | 0.05 |
| **35–39** | 0.08 | 0.26 | 0.16 | 0.18 | 0.04 | 0.07 | 0.08 | 0.05 |
| **40–44** | 0.13 | 0.41 | 0.16 | 0.14 | 0.06 | 0.12 | 0.08 | 0.08 |
| **45–49** | 0.20 | 0.51 | 0.18 | 0.10 | 0.08 | 0.14 | 0.14 | 0.08 |
| **50–54** | 0.24 | 0.57 | 0.24 | 0.10 | 0.11 | 0.22 | 0.18 | 0.12 |
| **55–59** | 0.32 | 0.79 | 0.40 | 0.20 | 0.12 | 0.37 | 0.21 | 0.26 |
| **60–64** | 0.32 | 0.89 | 0.63 | 0.35 | 0.15 | 0.51 | 0.46 | 0.34 |
| **65–69** | 0.37 | 0.89 | 0.87 | 0.45 | 0.21 | 0.72 | 0.81 | 0.54 |
| **70–74** | 0.47 | 0.97 | 0.77 | 0.43 | 0.34 | 1.04 | 0.80 | 0.63 |
| **75–79** | 0.43 | 0.85 | 0.75 | 0.35 | 0.44 | 1.13 | 0.96 | 0.62 |
| **80–84** | 0.45 | 0.56 | 0.57 | 0.23 | 0.49 | 1.09 | 0.73 | 0.51 |
| **85+** | 0.49 | 0.30 | 0.43 | 0.14 | 0.94 | 0.88 | 0.79 | 0.44 |

#### **Supplementary Table S7:** Summary statistics of subnational life expectancy by country and sex, 2019

Minimum, maximum, interquartile range (IQR), standard deviation (SD), and range of life expectancy (years) across first-level administrative divisions in Japan, Korea, and Taiwan, stratified by sex, with 95% confidence intervals from Monte Carlo simulation in parentheses.

| | **Male** | | | **Female** | | |
|---|---|---|---|---|---|---|
| | **Japan** | **Korea** | **Taiwan** | **Japan** | **Korea** | **Taiwan** |
| **Min** | 78.78 | 79.28 | 71.67 | 86.62 | 85.05 | 81.50 |
| | (78.40–79.14) | (78.98–79.43) | (70.72–72.63) | (86.08–86.80) | (84.46–85.41) | (80.67–81.87) |
| **Max** | 82.75 | 82.35 | 81.02 | 88.75 | 88.11 | 85.81 |
| | (82.55–83.17) | (82.16–82.60) | (80.69–81.40) | (88.76–89.79) | (87.62–89.51) | (85.39–86.27) |
| **IQR** | 0.79 | 1.01 | 2.28 | 0.62 | 0.67 | 1.42 |
| | (0.64–0.94) | (0.58–1.33) | (1.84–2.69) | (0.51–0.90) | (0.45–1.01) | (1.02–1.90) |
| **SD** | 0.68 | 0.84 | 2.05 | 0.52 | 0.77 | 1.06 |
| | (0.65–0.76) | (0.78–0.99) | (1.91–2.26) | (0.51–0.69) | (0.64–1.07) | (0.97–1.32) |
| **Range** | 3.97 | 3.07 | 9.36 | 2.13 | 3.06 | 4.31 |
| | (3.63–4.55) | (2.84–3.47) | (8.41–10.30) | (2.15–3.41) | (2.39–4.58) | (3.79–5.27) |

Abbreviations: IQR = interquartile range; SD = standard deviation.

Note: CIs for the minimum, maximum, SD and range are percentile intervals of each statistic computed within each simulation. Because the extremes of simulated values are biased apart, intervals for the maximum, SD and range are shifted upward and may exclude the point estimate (e.g., Japanese women).

**Supplementary Figure S1:** Life expectancy at birth (years) trend from 2000 to 2019, stratified by sex.

Trends in life expectancy at birth for males (a) and females (b) in Japan, Korea, Singapore, and Taiwan from 2000 to 2019.

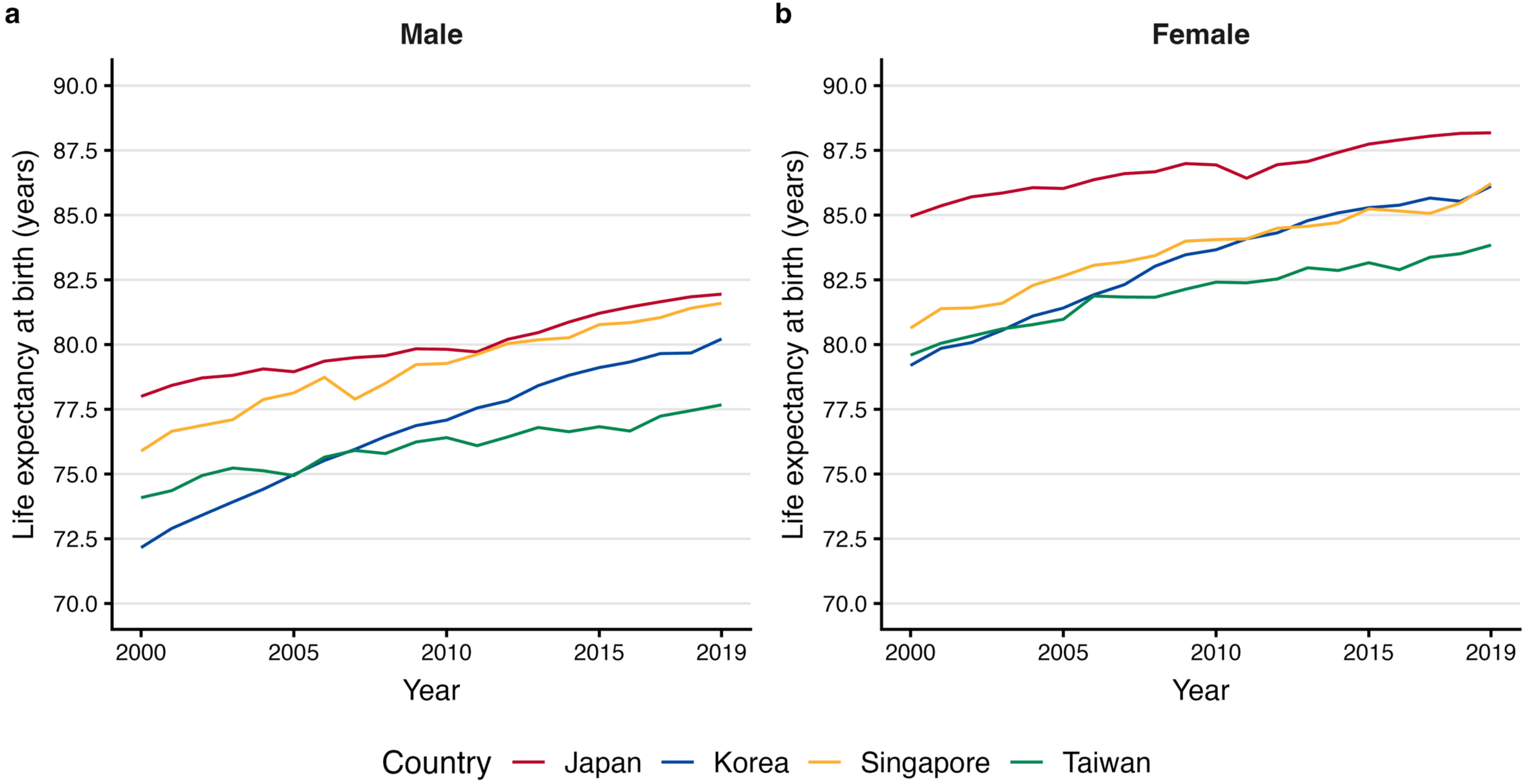

a
Male
Life expectancy at birth (years)
90.0
87.5
85.0
82.5
80.0
77.5
75.0
72.5
70.0
2000
2005
2010
2015
2019
Year
b
Female
Life expectancy at birth (years)
90.0
87.5
85.0
82.5
80.0
77.5
75.0
72.5
70.0
2000
2005
2010
2015
2019
Year
Country
Japan
Korea
Singapore
Taiwan

**Supplementary Figure S2:** Top ten cancer contributions to life expectancy change between 2000 and 2019, stratified by sex.

Positive values indicate years of life expectancy gained due to mortality reductions in the specified cancer site; negative values indicate years lost.

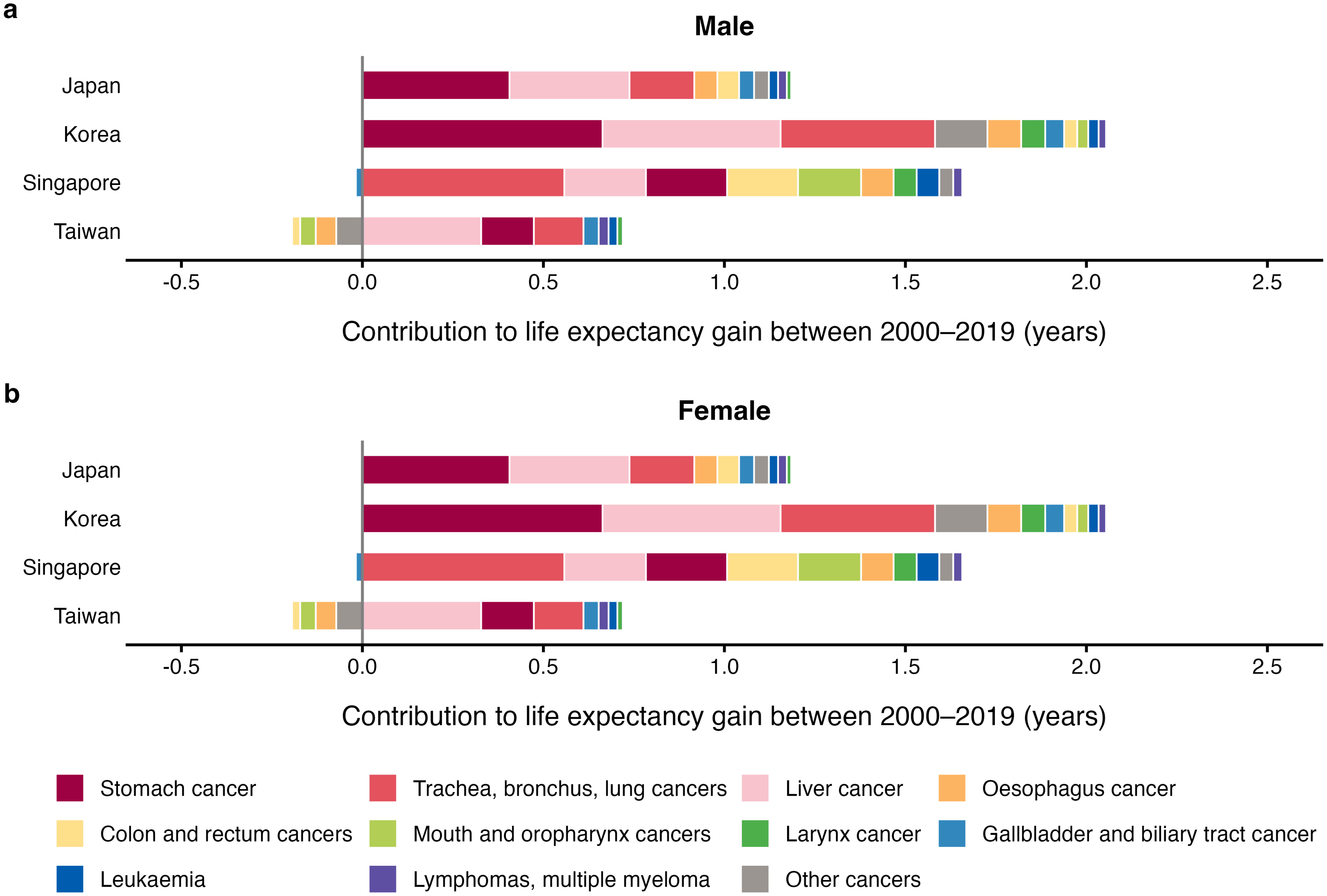

a
Male
Japan
Korea
Singapore
Taiwan
-0.5 0.0 0.5 1.0 1.5 2.0 2.5
Contribution to life expectancy gain between 2000–2019 (years)
b
Female
Japan
Korea
Singapore
Taiwan
-0.5 0.0 0.5 1.0 1.5 2.0 2.5
Contribution to life expectancy gain between 2000–2019 (years)
Stomach cancer
Trachea, bronchus, lung cancers
Liver cancer
Oesophagus cancer
Colon and rectum cancers
Mouth and oropharynx cancers
Larynx cancer
Gallbladder and biliary tract cancer
Leukaemia
Lymphomas, multiple myeloma
Other cancers

**Supplementary Figure S3:** Age-specific percentage contribution to life expectancy changes between 2000 and 2019, stratified by sex.

Age-specific percentage contribution of the gain in life expectancy between 2000 and 2019. Each bar represents the percentage (%) contributed by the specific age group to the overall net increase in life expectancy. Age groups are defined as neonates (0–27 days), infants (1–11 months), early childhood (1–4 years), and subsequent five-year intervals up to 85+ years.

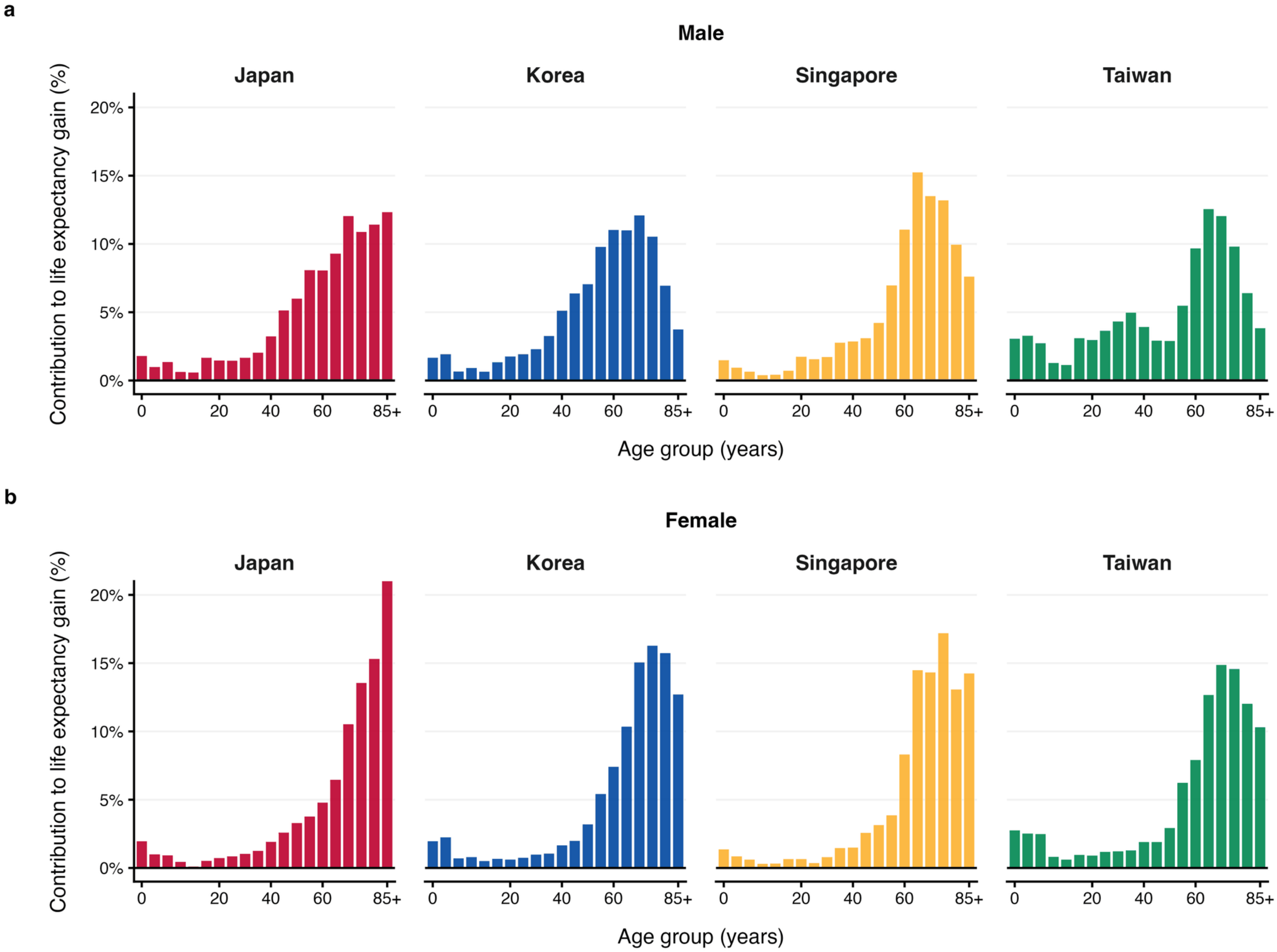

a
Male
Contribution to life expectancy gain (%)
Japan
Korea
Singapore
Taiwan
20%
15%
10%
5%
0%
0 20 40 60 85+
0 20 40 60 85+
0 20 40 60 85+
0 20 40 60 85+
Age group (years)
b
Female
Contribution to life expectancy gain (%)
Japan
Korea
Singapore
Taiwan
20%
15%
10%
5%
0%
0 20 40 60 85+
0 20 40 60 85+
0 20 40 60 85+
0 20 40 60 85+
Age group (years)

**Supplementary Figure S4:** Comparison of liver-related mortality trend in Taiwan: WHO GHE estimates versus Taiwan national death registration data.

The divergence highlights the underestimation of older-age cirrhosis mortality and the step changes and plateau in liver cancer mortality within the GHE modelling framework.

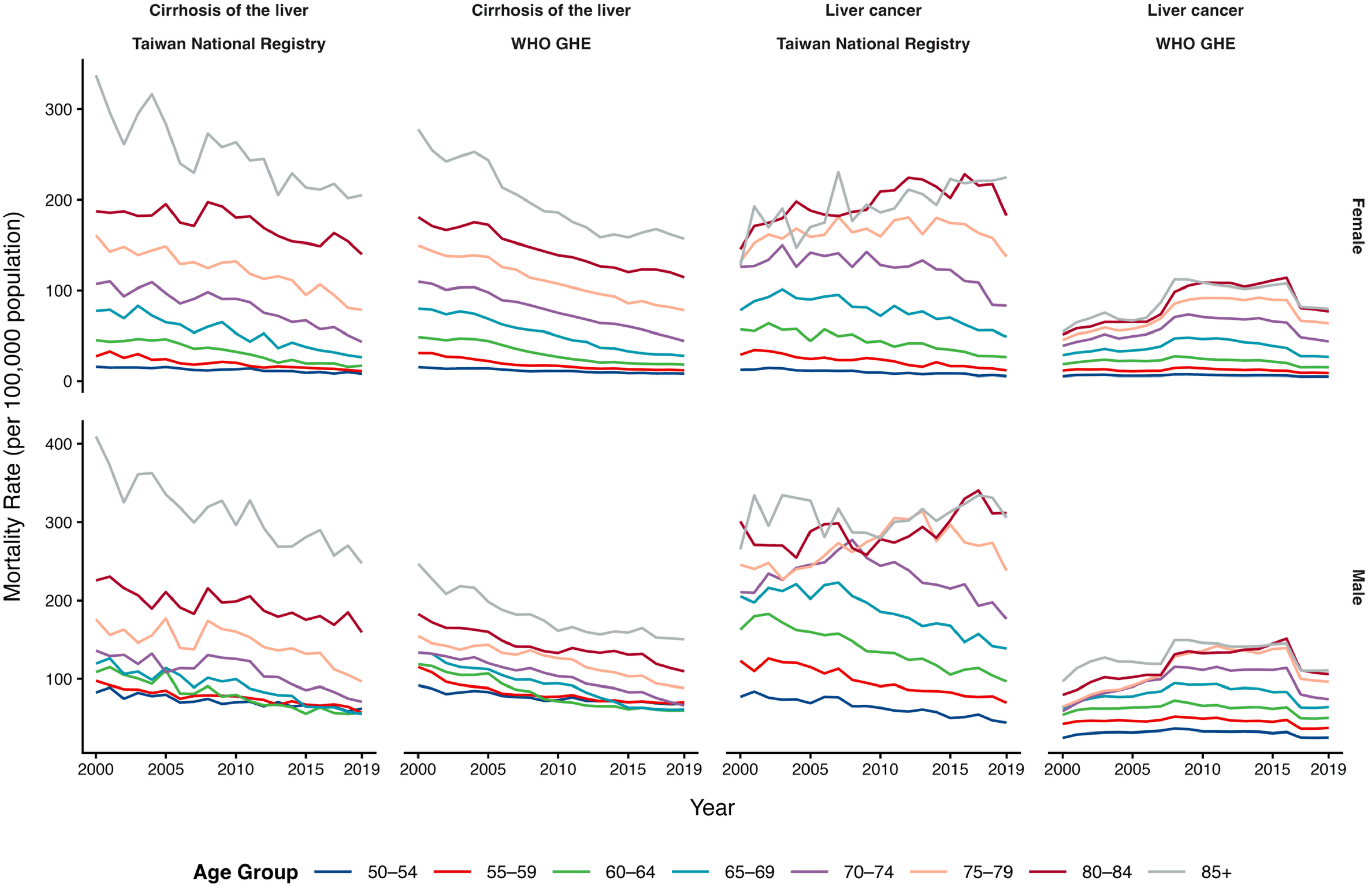

Cirrhosis of the liver
Taiwan National Registry
Cirrhosis of the liver
WHO GHE
Liver cancer
Taiwan National Registry
Liver cancer
WHO GHE
Mortality Rate (per 100,000 population)
300
200
100
0
Female
400
300
200
100
Male
2000 2005 2010 2015 2019
2000 2005 2010 2015 2019
2000 2005 2010 2015 2019
2000 2005 2010 2015 2019
Year
Age Group
50–54
55–59
60–64
65–69
70–74
75–79
80–84
85+

**Supplementary Figure S5:** Comparison of cause-specific mortality trend in Taiwan: WHO GHE estimates versus Taiwan national death registration data by sex.

The plots demonstrate consistent discrepancies, particularly the underestimation of cardiovascular mortality and the overestimation of neurological conditions (especially among females aged 85+) in the GHE database.

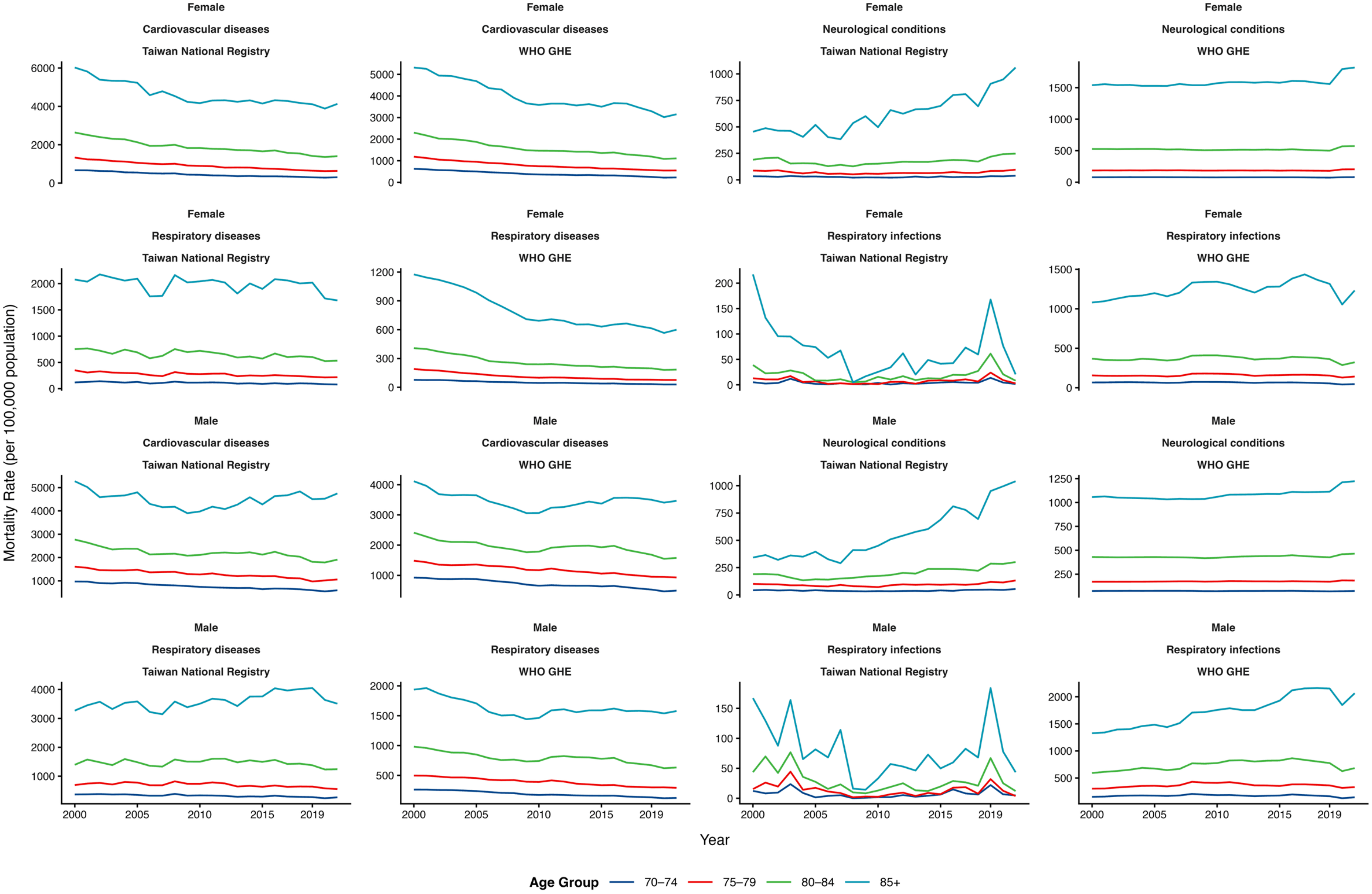

Mortality Rate (per 100,000 population)
Female
Cardiovascular diseases
Taiwan National Registry
6000
4000
2000
0
Female
Cardiovascular diseases
WHO GHE
5000
4000
3000
2000
1000
0
Female
Neurological conditions
Taiwan National Registry
1000
750
500
250
0
Female
Neurological conditions
WHO GHE
1500
1000
500
0
Female
Respiratory diseases
Taiwan National Registry
2000
1500
1000
500
0
Female
Respiratory diseases
WHO GHE
1200
900
600
300
0
Female
Respiratory infections
Taiwan National Registry
200
150
100
50
0
Female
Respiratory infections
WHO GHE
1500
1000
500
0
Male
Cardiovascular diseases
Taiwan National Registry
5000
4000
3000
2000
1000
Male
Cardiovascular diseases
WHO GHE
4000
3000
2000
1000
Male
Neurological conditions
Taiwan National Registry
1000
750
500
250
0
Male
Neurological conditions
WHO GHE
1250
1000
750
500
250
Male
Respiratory diseases
Taiwan National Registry
4000
3000
2000
1000
2000 2005 2010 2015 2019
Male
Respiratory diseases
WHO GHE
2000
1500
1000
500
2000 2005 2010 2015 2019
Male
Respiratory infections
Taiwan National Registry
150
100
50
0
2000 2005 2010 2015 2019
Male
Respiratory infections
WHO GHE
2000
1500
1000
500
2000 2005 2010 2015 2019
Year
Age Group 70–74 75–79 80–84 85+

8 Ministry of Health and Welfare, Taiwan. Indicator of National Health Expenditure. Taipei, 2025.

9 Institute for Health Metrics and Evaluation. Global Burden of Disease Study 2021 (GBD 2021) Adult Overweight and Obesity Prevalence Estimates and Forecasts 1990-2050. Seattle, United States of America: Institute for Health Metrics and Evaluation, 2025.

10 Global Burden of Disease Collaborative Network. Global Burden of Disease Study 2019 (GBD 2019) Smoking Tobacco Use Prevalence 1990-2019. Seattle, United States of America, 2021 doi:10.6069/FVQE-GR75.
